# Plasma and CSF Vascular Proteins Associated with White Matter Hyperintensities and Clinical Decline Across the Cognitive Spectrum

**DOI:** 10.64898/2026.12.09.26370073

**Authors:** Carlos Albarrán Morillo, Lukai Zheng, Elham Ghanbarian, Babak Khorsand, Carlos Cruchaga, Joshua D. Grill, Laura A. Rabin, Richard B. Lipton, S. Ahmad Sajjadi, Ali Ezzati, Alzheimer’s Disease Neuroimaging Initiative (ADNI)

**Affiliations:** Department of Neurology, University of California, Irvine, CA, USA; Center for Design, Discovery, and Data Analytics (3D Center) in Neurological Disorders, University of California, Irvine, CA, USA; Department of Neurology and Neurological Science, Stanford University, Stanford, CA 94305; Department of Psychiatry, Washington University in St. Louis; St. Louis, MO, 63110, USA; Alzheimer’s Disease Research Center, Institute for Memory Impairments and Neurological Disorders (UCI MIND), University of California, Irvine, CA, USA; Department of Psychiatry and Human Behavior, University of California, Irvine, CA, USA; Department of Neurobiology and Behavior, University of California, Irvine, CA, USA; Brooklyn College and The Graduate Center of The City University of New York, New York, NY, USA; Department of Neurology, Albert Einstein College of Medicine, Bronx, NY, USA; Department of Epidemiology and Biostatistics, University of California, Irvine, CA, USA

**Keywords:** White matter hyperintensities (WMH), Vascular proteins, Plasma biomarkers, Cerebrospinal fluid (CSF), Alzheimer’s disease, Clinical progression, NULISAseq, Proteomics, Placental growth factor (PlGF), Monocyte chemoattractant protein-1 (MCP-1), Vascular endothelial growth factor D (VEGF-D), Vascular cell adhesion molecule-1 (VCAM-1), Tissue inhibitor of metalloproteinases-3 (TIMP-3), Intercellular adhesion molecule-1 (ICAM-1)

## Abstract

**INTRODUCTION:** White matter hyperintensities (WMH) incompletely capture neurovascular processes relevant to cognitive decline. We examined vascular-related proteins measured in matched plasma and cerebrospinal fluid (CSF) in relation to WMH burden and clinical progression.

**METHODS:** We analyzed 16 vascular proteins using NULISAseq in paired plasma and CSF samples from 994 Alzheimer’s Disease Neuroimaging Initiative (ADNI) participants. Associations with baseline WMH burden, four-year WMH progression, and longitudinal change in Clinical Dementia Rating–Sum of Boxes (CDR-SB) scores were examined in outcome-specific subsets. Regression and mixed-effects models included sequential adjustment for demographics, APOE ε4, vascular risk, amyloid, and diagnosis, with additional adjustment for tau in smaller subsets. Paired-fluid residual analyses and adjustment for baseline WMH evaluated clinical associations. Multiple testing was controlled using the false discovery rate.

**RESULTS:** Higher CSF placental growth factor (PlGF) was associated with greater baseline WMH burden after adjustment for demographics, cardiovascular risk, amyloid burden, and baseline CDR-SB (B = 0.129, adjusted p< .001), including its CSF-enriched signal (B = 0.126, adjusted p < .001). No protein was associated with WMH progression after multiple-testing correction. Faster worsening of CDR-SB scores was associated with higher CSF MCP-1 (B = 0.022, adjusted p < .001), CSF VCAM-1 (B = 0.015, adjusted p = .006), CSF PlGF (B = 0.014, adjusted p = .009), and plasma VEGF-D, CSF ICAM-1, and CSF TIMP-3 (all adjusted p ≤ .022). CSF-enriched MCP-1 (B = 0.015, adjusted p= .017) and plasma-enriched VEGF-D (B = 0.012, adjusted p= .021) were also associated with worsening CDR-SB scores. Associations of CSF MCP-1, VCAM-1, TIMP-3, and CSF-enriched MCP-1 with CDR-SB worsening remained after adjustment for baseline WMH.

**DISCUSSION:** Selected vascular protein in CSF and plasma VEGF-D measures may capture aspects of clinical progression not fully reflected by WMH burden.

## 1. Introduction

White matter hyperintensities (WMH) on magnetic resonance imaging (MRI) are a frequent manifestation of cerebral small vessel disease and are associated with stroke, cognitive impairment, and dementia [1,2]. The pathophysiological processes underlying WMH are heterogeneous and include endothelial dysfunction, blood–brain barrier disruption, impaired cerebral perfusion, and inflammation [3–5]. WMH commonly coexist with Alzheimer’s disease (AD) pathology, and both cerebrovascular injury and AD-related pathology can contribute to cognitive impairment [6]. In addition, WMH burden is higher in carriers of genes for dominantly inherited AD and in those with elevated polygenic risk scores for AD [7,8]. However, WMH volume is a relatively coarse structural measure, and MRI-visible lesions do not fully capture the vascular and inflammatory abnormalities that may contribute to clinical deterioration.

Soluble proteins offer an opportunity to study these vascular and inflammatory processes alongside clinical and imaging measures. Placental growth factor (PlGF), an angiogenic signaling protein, has been associated with white matter lesions and vascular cognitive impairment in cerebrospinal fluid (CSF) and plasma studies [9-11]. CSF monocyte chemoattractant protein 1 (MCP-1/CCL2), endothelial adhesion molecules, and other vascular signaling proteins have also been linked to cognitive impairment or decline [12-15]. Hristovska et al. identified shared and distinct CSF proteomic signatures across white matter lesions, microbleeds, and infarcts, highlighting extracellular matrix remodeling and vascular dysfunction [16]. Caro et al. found that CSF and plasma proteins associated with cerebral small vessel disease, including WMH volume, with partly distinct associations across fluids [17]. Because plasma and CSF concentrations of the same protein may be weakly correlated [18], analyses of paired samples could help clarify whether protein associations with neuroimaging measures and longitudinal clinical outcomes differ in plasma and CSF. Whether these associations persist after accounting for amyloid burden, vascular risk, and WMH burden remains uncertain.

In this study, we examined associations of 16 vascular proteins selected for their involvement in angiogenesis, endothelial and blood-brain-barrier function, vascular remodeling, inflammation, and cellular stress, measured in paired plasma and CSF samples from participants in the Alzheimer’s Disease Neuroimaging Initiative (ADNI) with three related but distinct outcomes: baseline WMH burden, subsequent change in WMH volume, and clinical decline assessed by the Clinical Dementia Rating—Sum of Boxes (CDR-SB). Our primary objective was to identify protein associations with clinical progression after accounting for major demographic, vascular risk factors, and AD-related factors, while also characterizing associations with WMH burden and progression. Secondary analyses compared compartment-residualized protein signals and examined whether adjustment for baseline WMH volume attenuated protein associations with clinical progression. We hypothesized that vascular proteins associated with baseline WMH burden would differ from those associated with subsequent cognitive and functional decline and that plasma and CSF measurements would show partly independent associations with clinical progression.

## 2. Methods

### 2.1 Participants

#### 2.1.1 ADNI study design

Data were obtained from ADNI (adni.loni.usc.edu), a multicenter, longitudinal observational study launched in 2003 as a public–private partnership. ADNI aims to evaluate neuroimaging, fluid biomarkers, and clinical and neuropsychological assessments for characterizing Alzheimer’s disease (AD) pathology and progression. The study comprises successive phases, including ADNI1, ADNIGO, ADNI2, ADNI3, and ADNI4, which have expanded participant recruitment, follow-up, and biomarker assessments over time. Participants span the cognitive spectrum from normal cognition to dementia and undergo standardized clinical, cognitive, neuroimaging, and biomarker assessments. ADNI was approved by the institutional review boards of all participating institutions, and written informed consent was obtained from all participants. Detailed study protocols are available on the ADNI website.

#### 2.1.2 Study participants

Participants were eligible if paired plasma and CSF NULISAseq protein measurements were available within 365 days of one another (n = 1,407). Baseline WMH MRI and CDR-SB assessments were linked to the closest protein collection date within the same 365-day window. The baseline analytic sample comprised 994 participants with protein, WMH, and CDR-SB data; 968 had complete demographic and covariate information. Amyloid PET and tau PET were available for 959 and 329 participants, respectively. As sample sizes decreased with successive covariate adjustment, we report the sample size for each model.

Longitudinal WMH analyses included 816 participants with at least two MRI assessments (4,404 observations). Because follow-up beyond 4 years was sparse and varied across ADNI phases, primary WMH progression analyses used the first 4 years (800 participants; 3,279 observations); the full follow-up was retained for sensitivity analyses. Sequentially adjusted longitudinal WMH models included 791 participants with demographic/APOE data, 787 with amyloid PET, and 186 with tau PET. Longitudinal CDR-SB analyses included 890 participants with at least two assessments (4,148 observations), with 873, 870, and 247 participants in corresponding covariate, amyloid, and tau PET subsets. Participant selection criteria and analytic sample sizes are summarized in Figure 1.

**Figure 1.**
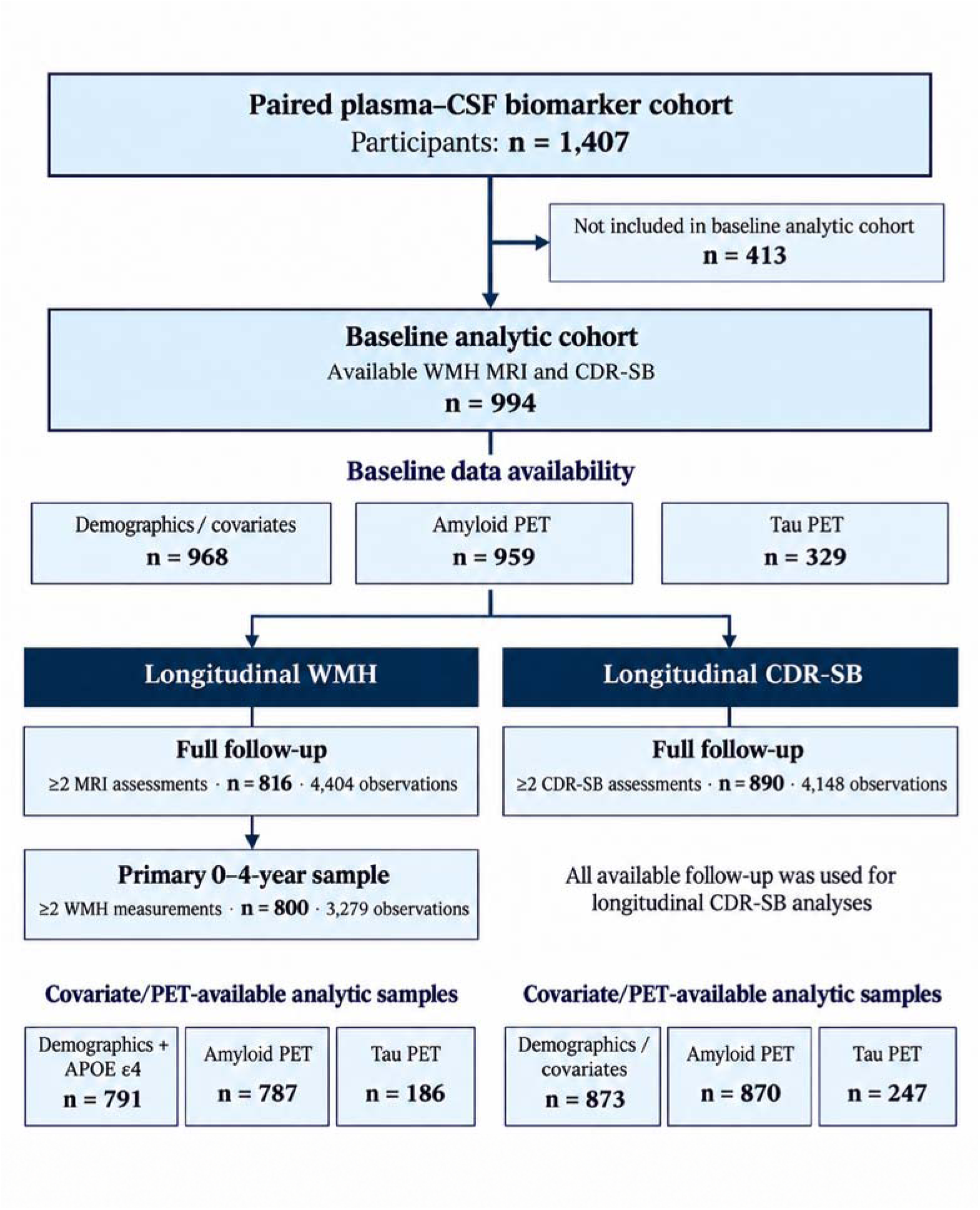
Participant selection and analytic samples. The diagram shows the baseline cohort, longitudinal WMH and CDR-SB samples, and data availability for cumulative adjustment models. Of 1,407 participants with paired plasma and CSF protein measurements, 413 were excluded because matched baseline WMH MRI and/or CDR-SB assessments were unavailable within 365 days of protein collection.

### 2.2 Study measures

#### 2.2.1 Plasma and CSF vascular proteins

Plasma and cerebrospinal fluid (CSF) proteins were measured at the Banner Sun Health Research Institute using the Alamar NULISAseq CNS Disease Panel 120 (Alamar Biosciences), a multiplex proteomic platform based on nucleic acid-linked immuno-sandwich assays [19,20]. Samples were stored at −80°C, thawed, centrifuged at 2,200 × g for 10 minutes, and analyzed using 25 µL of supernatant on the automated ARGO HT system. Protein measurements were provided as NULISA Protein Quantification (NPQ) values following internal and inter-plate control normalization and log2 transformation.

Assay quality control included sample, internal, inter-plate, and negative controls. The median intra-plate and inter-plate coefficients of variation were 5.86% and 11.8%, respectively. Target detectability, defined as the proportion of samples with measurements above the limit of detection, was at least 50% for 96.2% of targets in plasma and 85.3% in CSF [20].

We selected 16 vascular proteins from the CNS Disease Panel 120 based on previous evidence linking them to cerebral small vessel disease, WMH, vascular dysfunction, and related biological pathways. These included proteins involved in angiogenesis and vascular signaling: placental growth factor (PlGF), vascular endothelial growth factor A (VEGF-A), vascular endothelial growth factor D (VEGF-D), VEGF receptor 1 (VEGFR1), VEGF receptor 2 (VEGFR2), and TIE2 [9,10,21,22]; endothelial and blood–brain barrier remodeling: platelet-derived growth factor receptor β (PDGFRβ), intercellular adhesion molecule 1 (ICAM-1), vascular cell adhesion molecule 1 (VCAM-1), tissue inhibitor of metalloproteinases 3 (TIMP-3), and neprilysin (MME) [23,24,26,27]; inflammation and vascular injury: serum amyloid A1 (SAA1) and monocyte chemoattractant protein 1 (MCP-1) [9,25,28]; cellular stress and senescence: growth differentiation factor 15 (GDF-15) and insulin-like growth factor-binding protein 7 (IGFBP-7) [29,30]; and fibroblast growth factor signaling: fibroblast growth factor 2 (FGF-2) [31]. We measured all 16 proteins in plasma and CSF, yielding 32 protein measurements per participant. Table S1 summarizes the selected proteins and their biological functions. We initially considered C-reactive protein (CRP) but excluded it because of assay quality limitations. We standardized plasma and CSF protein measurements separately before statistical analysis.

#### 2.2.2 Clinical and cardiovascular risk measures

Cognitive and functional impairment was assessed using the Clinical Dementia Rating Sum of Boxes (CDR-SB), which combines ratings across six domains: memory, orientation, judgment and problem solving, community affairs, home and hobbies, and personal care. Each domain is rated from 0 (no impairment) to 3 (severe impairment), and the ratings are summed to produce a total score ranging from 0 to 18, with higher scores indicating greater impairment [32].

Clinical diagnosis was classified as cognitively unimpaired (CU), mild cognitive impairment (MCI), or dementia. In the original ADNI protocol, CU participants had no significant memory impairment, an MMSE score of 24–30, and a global CDR score of 0. MCI was characterized by subjective memory complaints, objective memory impairment, largely preserved daily functioning, an MMSE score of 24–30, and a global CDR score of 0.5. Participants with mild AD dementia met criteria for probable AD, with MMSE scores of 20–26 and global CDR scores of 0.5 or 1 [33].

Cardiovascular risk was quantified using the Framingham Risk Score (FRS) obtained from the ADSP-PHC harmonized cardiovascular risk dataset. The score was calculated using the BMI-based 2008 Framingham risk algorithm, implemented through the ascvd_10y_frs_simple function in the R package CVrisk. This algorithm combines age, sex, body mass index, systolic blood pressure, antihypertensive medication use, smoking status, and diabetes to estimate the 10-year probability of a cardiovascular disease event [34].

#### 2.2.3 Neuroimaging

##### White Matter Hyperintensities

WMH volumes were obtained from ADNI using measurements generated by the University of California, Davis (UC Davis) Imaging of Dementia and Aging Laboratory. WMH burden was quantified from three-dimensional T1-weighted and fluid-attenuated inversion recovery (FLAIR) MRI sequences using an automated segmentation pipeline [35,36]. Briefly, non-brain tissues were removed from T1-weighted images, and FLAIR images were co-registered to the corresponding T1-weighted images using the FMRIB Linear Image Registration Tool (FLIRT). Images underwent intensity inhomogeneity correction and nonlinear registration to a common anatomical template. WMH segmentation was performed using a modified Bayesian approach incorporating voxel intensity distributions, spatial probability maps, and tissue classification constraints. WMH probability maps were thresholded to generate binary lesion masks, which were subsequently transformed into native space for volumetric quantification [35,36]. The UC Davis dataset also provided total brain volume (TOTAL_BRAIN), corresponding to the sum of segmented gray matter, white matter, cerebrospinal fluid, and WMH volumes.

##### Amyloid and tau PET

Amyloid and tau positron emission tomography (PET) data were obtained from the Alzheimer’s Disease Sequencing Project Phenotype Harmonization Consortium (ADSP-PHC), Release 3 (December 2024; NIAGADS ng00067.v15). The ADSP-PHC is a National Institute on Aging–funded initiative established to integrate and harmonize clinical, cognitive, neuroimaging, and biomarker data across multiple Alzheimer’s disease research cohorts. This release includes harmonized phenotypic data from 37,720 participants, restricted to individuals with ADSP sequencing data. For the present study, PET measures were obtained from participants in the ADNI [37].

PET measures were derived from an MRI-independent processing pipeline using standardized template-based image normalization and regional tracer uptake quantification [38]. Amyloid burden was quantified using global cortical standardized uptake value ratios (SUVRs), normalized to the whole cerebellum and converted to Centiloid (CL) units using tracer-specific transformations [38-40]. Amyloid positivity was defined as ≥25 CL [41].

Tau PET burden was quantified using ¹ F-flortaucipir SUVRs, with the inferior cerebellar gray matter as the reference region [38]. A meta-temporal tau composite was calculated as the volume-weighted average of bilateral entorhinal cortex, amygdala, parahippocampal gyrus, fusiform gyrus, inferior temporal cortex, and middle temporal cortex, capturing tau accumulation across medial and lateral temporal regions [42]. Meta-temporal tau SUVR was included as a continuous measure of tau pathology in the statistical analyses.

### 2.3 Statistical analysis

Descriptive statistics were used to summarize participant characteristics and data availability. Spearman correlations were used to examine associations among the 32 individual plasma and CSF vascular protein measures, including the 16 matched plasma–CSF protein pairs, and their relationships with baseline WMH, CDR-SB, and AD pathology measures, including continuous amyloid burden (Centiloids) and meta-temporal tau PET SUVR.

Cross-sectional protein associations with baseline WMH and CDR-SB were evaluated using linear regression. WMH volume in milliliters was transformed as ln(1 + WMH) and residualized on contemporaneous total brain volume (TOTAL_BRAIN); the resulting residual was analyzed at baseline and subsequent MRI visits. CDR-SB was transformed as ln(1 + CDR-SB) to accommodate zero scores and right skew. Plasma and CSF proteins were separately standardized. Six cumulative adjustment models were specified: protein alone (M1); plus age, sex, education, and APOE ε4 carrier status (M2); plus FRS (M3); plus continuous amyloid PET Centiloids (M4); plus baseline CDR-SB as a measure of initial clinical severity (M5) except for models examining baseline CDR-SB; and plus continuous meta-temporal tau PET SUVR in the smaller PET subset (M6).

Associations of baseline protein levels with subsequent WMH and CDR-SB trajectories were estimated using linear mixed-effects models with fixed effects for time, protein, and protein × time, and participant-specific random intercepts and time slopes. Time was measured in years from the relevant baseline outcome assessment. The M1-M6 covariates were entered as main effects, following the same sequential model framework. Primary longitudinal WMH models included the first 4 years; all available MRI follow-up was examined in sensitivity analyses. CDR-SB analyses used all available clinical follow-up. Protein × time coefficients represent differences in annual change on the transformed outcome scale per 1-SD higher baseline protein.

Additionally, baseline WMH burden was evaluated as a correlate of baseline CDR-SB and as a predictor of subsequent change in CDR-SB, using the corresponding regression and mixed-effects specifications.

Exploratory effect-modification analyses tested interactions of baseline proteins with amyloid positivity, FRS, and baseline clinical diagnosis for WMH outcomes, and additionally with baseline WMH for CDR-SB outcomes. Amyloid positivity was defined by a Centiloid of 25 or above; FRS was mean-centered, and baseline WMH was standardized for interaction models. Longitudinal specifications included protein × moderator × time terms; categorical moderators were evaluated with overall Wald tests. These analyses were considered secondary to the main protein associations.

For individual proteins associated with an outcome at FDR-adjusted p< .05 in M5, paired-fluid analyses tested whether the CSF and plasma measurements provided related or differing information. To obtain ‘CSF-enriched’ and ‘plasma-enriched’ statistical signals, separately standardized CSF values were residualized on the matching plasma values, age, and sex, and standardized plasma values were residualized on their matching CSF values, age, and sex. Both residualized measures were entered jointly in outcome models; separate models provided sensitivity analyses. Longitudinal analyses included residualized signal × time interactions. These residuals indicate conditional variation in the measured fluid, not the anatomical site where a protein originated.

For vascular proteins associated with longitudinal CDR-SB after correction for multiple comparisons in M5, additional models included baseline WMH burden and its interaction with time to assess whether protein associations persisted after accounting for WMH. When an association did not remain significant after adjustment for baseline WMH, an exploratory path analysis was performed to evaluate the indirect association through WMH burden. The indirect association was estimated as the product of coefficients (a × b), where a represents the association between baseline protein levels and baseline WMH and b represents the association between baseline WMH and longitudinal CDR-SB progression, conditional on protein levels. The 95% confidence intervals were obtained from 1,000 participant-level bootstrap resamples.

Multiple comparisons were controlled using the Benjamini–Hochberg false discovery rate (FDR) procedure. For individual protein analyses, FDR correction was applied across the 32 plasma and CSF protein measures separately for each outcome and adjustment model (M1–M6). For effect-modification analyses, correction was applied across the 32 protein measures separately for each moderator. In paired plasma–CSF analyses, FDR correction was applied separately for each outcome and model type (joint residual or compartment-specific sensitivity), across the tested individual protein signals. Statistical significance was defined as FDR-adjusted p< .05, with nominal associations reported at two-sided p < .05. An exploratory simulation-based power analysis was performed using the four-year M5 mixed-effects model. We simulated 120,000 correlated test statistics, applied BH-FDR correction across 32 proteins, and estimated the minimum detectable effect at 90% power and the power to detect the observed CSF PlGF association.

All analyses were performed in Python.

## 3. Results

### 3.1 Cohort characteristics

The baseline sample included 994 participants; demographic and key covariate data were available for 968 (Table 1). Mean age was 72.0 (SD, 7.1) years, mean education was 16.4 (SD, 2.5) years, and 485 (50.1%) were female, and 427 (44.1%) carried APOE ε4. Among 910 participants with diagnostic data, 376 (41.3%) were cognitively unimpaired, 429 (47.1%) had mild cognitive impairment, and 105 (11.5%) had dementia. Median baseline CDR-SB was 0.5 (IQR, 0.0-2.0), and WMH volume was 2.8 mL (IQR, 1.2-6.6). Amyloid PET was available in 959 participants, including 453 (47.2%) with amyloid positivity; 329 had tau PET.

**Table 1.**
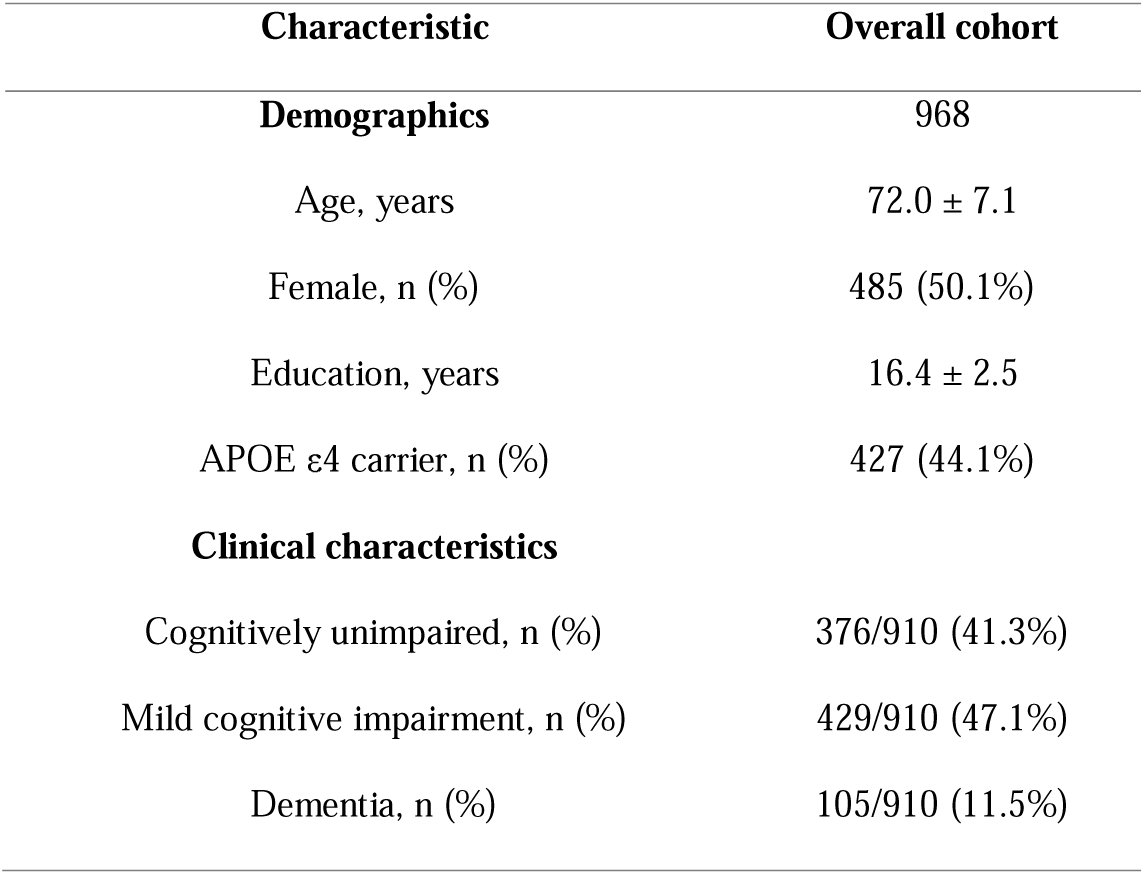
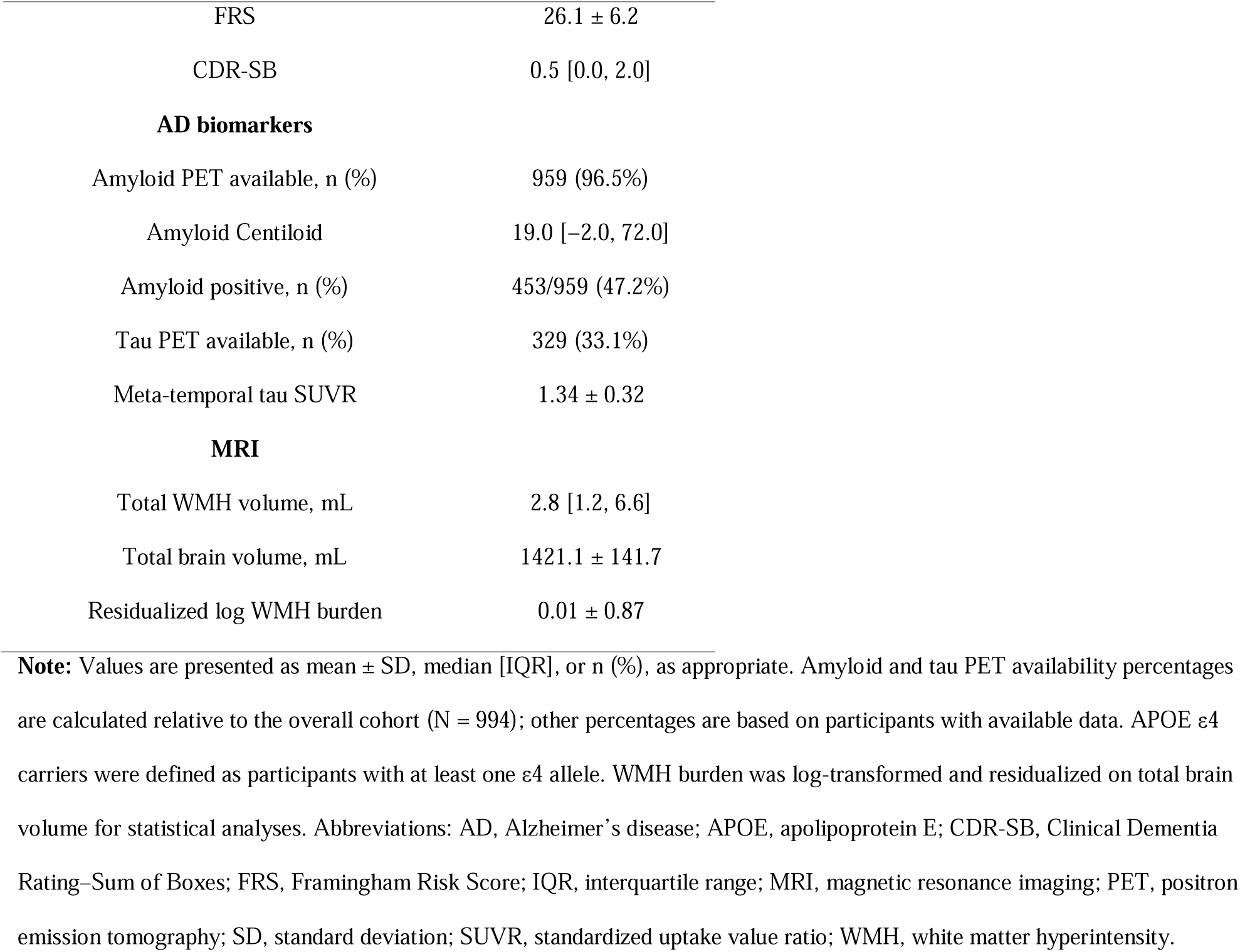
Participant characteristics at baseline.

| **Characteristic** | **Overall cohort** |
|---|---|
| **Demographics** | 968 |
| Age, years | 72.0 ± 7.1 |
| Female, n (%) | 485 (50.1%) |
| Education, years | 16.4 ± 2.5 |
| APOE ε4 carrier, n (%) | 427 (44.1%) |
| **Clinical characteristics** |  |
| Cognitively unimpaired, n (%) | 376/910 (41.3%) |
| Mild cognitive impairment, n (%) | 429/910 (47.1%) |
| Dementia, n (%) | 105/910 (11.5%) |
| FRS | 26.1 ± 6.2 |
| CDR-SB | 0.5 [0.0, 2.0] |
| **AD biomarkers** |  |
| Amyloid PET available, n (%) | 959 (96.5%) |
| Amyloid Centiloid | 19.0 [−2.0, 72.0] |
| Amyloid positive, n (%) | 453/959 (47.2%) |
| Tau PET available, n (%) | 329 (33.1%) |
| Meta-temporal tau SUVR | 1.34 ± 0.32 |
| **MRI** |  |
| Total WMH volume, mL | 2.8 [1.2, 6.6] |
| Total brain volume, mL | 1421.1 ± 141.7 |
| Residualized log WMH burden | 0.01 ± 0.87 |

**Note:** Values are presented as mean ± SD, median [IQR], or n (%), as appropriate. Amyloid and tau PET availability percentages are calculated relative to the overall cohort (N = 994); other percentages are based on participants with available data. APOE ε4 carriers were defined as participants with at least one ε4 allele. WMH burden was log-transformed and residualized on total brain volume for statistical analyses. Abbreviations: AD, Alzheimer’s disease; APOE, apolipoprotein E; CDR-SB, Clinical Dementia Rating–Sum of Boxes; FRS, Framingham Risk Score; IQR, interquartile range; MRI, magnetic resonance imaging; PET, positron emission tomography; SD, standard deviation; SUVR, standardized uptake value ratio; WMH, white matter hyperintensity.

Repeated WMH assessments were available for 816 participants, including 800 participants with at least two measurements within 4 years. Annual follow-up availability varied substantially: 367 participants had a Year-4 assessment versus 107 at Year 5, and only 56 were observed in both windows. Greater Year-4 WMH change was associated with lower odds of Year-5 observation (OR per 1-SD increase, 0.63; 95% CI, 0.47-0.85; adjusted p= .018). Because later observations may not represent a comparable subset across ADNI phases, the first 4 years were selected as the primary WMH analysis window, with longer-term analyses reported as sensitivity results (Table S2).

### 3.2 Correlations among vascular proteins, WMH, CDR-SB, and AD pathology

Among the 32 individual plasma and CSF protein measures, 217 of 496 pairwise correlations remained significant after FDR correction (Table S3), and 11 of 16 matched plasma-CSF protein pairs were significantly correlated (Table S4). The strongest correlations with WMH were observed for CSF PlGF (ρ = 0.262), plasma IGFBP-7 (ρ = 0.210), and plasma GDF-15 (ρ = 0.209; all adjusted p< .001) (Table S5). Correlations with CDR-SB were weaker, with CSF MCP-1 showing the strongest association (ρ = 0.131, adjusted p = .001) (Table S6). CSF TIMP-3 showed the strongest correlation with amyloid (ρ = 0.126, adjusted p= .002), while no individual protein was significantly correlated with tau after FDR correction (Table S7). Amyloid and tau were each positively correlated with both WMH (amyloid: ρ = 0.180; tau: ρ = 0.144) and CDR-SB (amyloid: ρ = 0.372; tau: ρ = 0.373; all p ≤ .009).

### 3.3 Associations of vascular proteins with baseline and longitudinal WMH

CSF PlGF was the only individual protein associated with higher baseline WMH after FDR correction across M1-M5 (Figure 2). The association was attenuated from M1 (B = 0.244, SE = 0.028, adjusted p < .001) to M5 (B = 0.129, SE = 0.027, adjusted p < .001) but was absent in the smaller tau-PET subset (M6: B = 0.002, SE = 0.046, adjusted p = .994). Restricting M5 to this same subset without tau adjustment yielded a similarly null estimate (B = 0.003, SE = 0.046, adjusted p = .963), indicating that the difference across models cannot be attributed specifically to tau adjustment.

**Figure 2.**
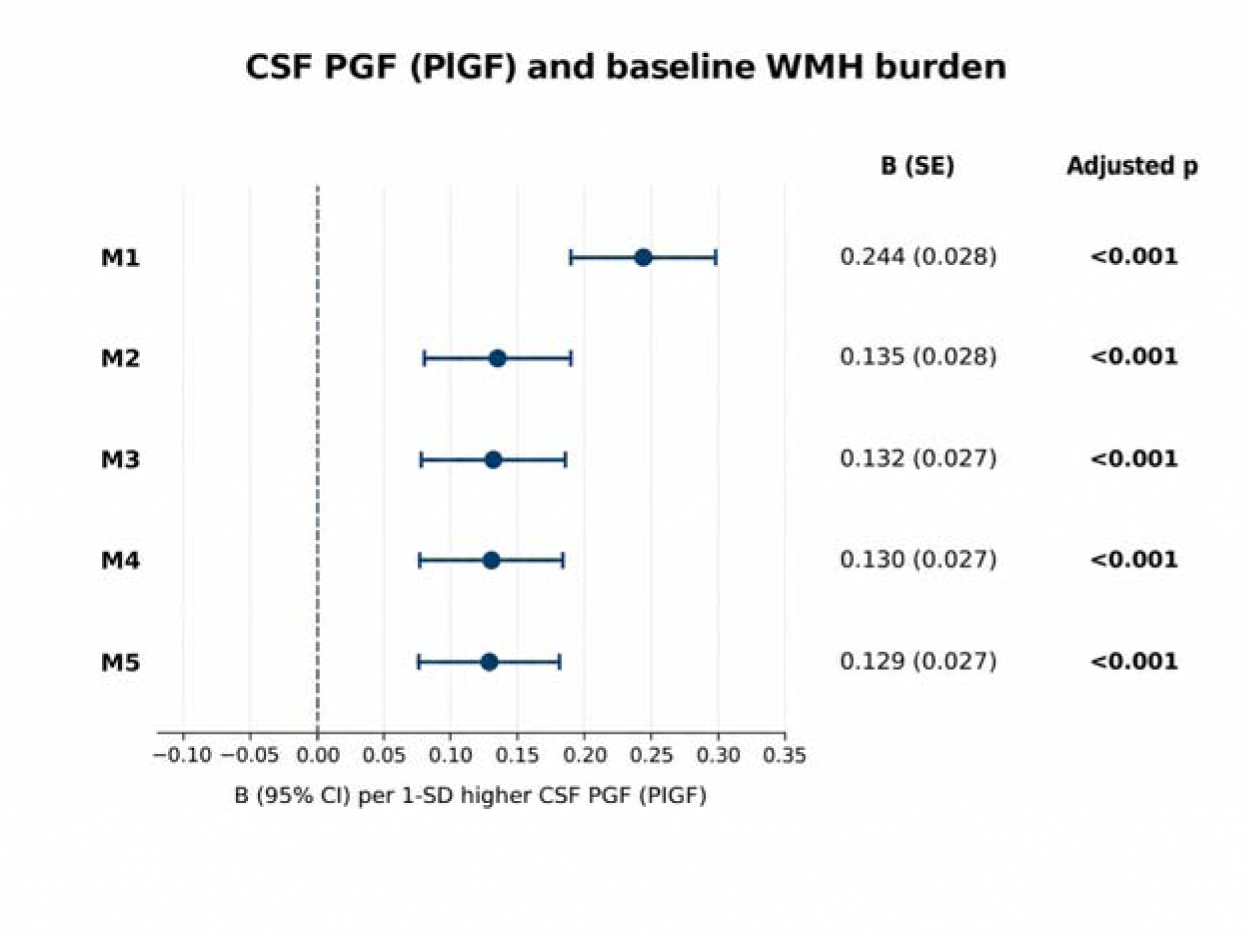
Association between CSF PlGF and baseline white matter hyperintensity burden across sequentially adjusted models. Points represent regression coefficients (B) per 1-SD higher CSF PlGF level, with error bars indicating 95% confidence intervals (CIs). White matter hyperintensity (WMH) volume was transformed as ln(1 + WMH volume in mL) and residualized against total brain volume. Models were cumulatively adjusted as follows: M1, CSF PlGF only; M2, additionally adjusted for age, sex, education, and APOE ε4 status; M3, additionally adjusted for Framingham Risk Score; M4, additionally adjusted for amyloid PET Centiloids; and M5, additionally adjusted for baseline CDR-SB. Sample sizes were 994 (M1), 968 (M2), 960 (M3), 959 (M4), and 959 (M5) participants. B (SE) indicates the regression coefficient and standard error. Adjusted p values were calculated across the 32 individual proteins within each model.

In the primary four-year WMH analysis, no individual protein showed a statistically significant association after FDR correction with longitudinal WMH change in M1-M5. CSF PlGF was nominally associated with faster progression (M5: B = 0.010, SE = 0.004, p = .023) but did not survive correction (adjusted p = .516; Table S8). An exploratory simulation-based power analysis using M5 estimated that an association of B = 0.019 would be required for 90% power after BH-FDR correction across 32 proteins. The estimated power to detect the observed association (B = 0.010) was approximately 23%.

Analyses including all available follow-up likewise identified no FDR-significant M1-M5 associations (Table S9). A negative CSF VEGFR2 association emerged in the smaller tau-PET subset (M6: B = -0.028, adjusted p = .032 at four years; B = -0.015, adjusted p = .042 over all follow-up), a finding confined to the smaller subset that requires cautious interpretation.

No interactions survived FDR correction for baseline WMH burden or 4-year WMH progression. Nominal interactions were observed for selected proteins, including CSF PlGF × amyloid status for baseline WMH (Table S10). Sensitivity analyses using all available WMH follow-up similarly identified no FDR-significant interactions.

### 3.4 Paired CSF–plasma PlGF analysis of baseline WMH

Plasma and CSF PlGF were weakly positively correlated (N = 994, Spearman ρ = 0.154, adjusted p < .001; Table S4). In jointly adjusted residual models, the CSF-enriched PlGF signal was associated with greater baseline WMH burden (B = 0.126, SE = 0.027, adjusted p < .001), while the plasma-enriched signal was not (B = 0.026, SE = 0.024, adjusted p = .267; Table 2). Results were consistent in compartment-specific sensitivity analyses, with a significant association for the CSF-enriched signal (B = 0.125, SE = 0.026, adjusted p < .001), but not the plasma-enriched signal (B = 0.022, SE = 0.025, adjusted p = .366).

**Table 2.** Paired CSF–plasma PlGF associations with baseline WMH burden.

| **Model** | **Compartment** | **B (SE)** | **Adjusted p** |
|---|---|---|---|
| **Joint residual** | CSF-enriched | 0.126 (0.027) | <.001 |
| **Joint residual** | Plasma-enriched | 0.026 (0.024) | .267 |
| **CSF-only sensitivity** | CSF-enriched | 0.125 (0.026) | <.001 |
| **Plasma-only sensitivity** | Plasma-enriched | 0.022 (0.025) | .366 |

**Note:** B represents the association of compartment-enriched PlGF signals with baseline WMH burden, transformed as ln(1 + WMH volume in mL) and residualized for total brain volume. In joint residual models, CSF- and plasma-enriched signals were included simultaneously, while sensitivity models examined each signal separately. Compartment-enriched signals were derived from paired plasma and CSF protein measurements, adjusting for age and sex. Baseline models were adjusted for age, sex, education, APOE ε4 status, cardiovascular risk, continuous amyloid burden, and baseline CDR-SB (M5).

### 3.5 Associations of baseline WMH with baseline and longitudinal CDR-SB

Greater baseline WMH burden was associated with higher baseline CDR-SB across models M1–M4 (M4: B = 0.085, SE = 0.019, p < .001), including the tau-adjusted subset (M6: B = 0.070, SE = 0.035, p = .045). Greater baseline WMH burden was also associated with faster longitudinal CDR-SB progression across all models, including M5 (B = 0.023, SE = 0.004, p < .001) and the tau-adjusted M6 model (B = 0.016, SE = 0.007, p = .014; Table S11).

### 3.6 Associations of vascular proteins with baseline and longitudinal CDR-SB

No individual vascular protein was associated with baseline CDR-SB after FDR correction. In longitudinal analyses, six proteins were associated with faster CDR-SB progression after FDR correction in models M1-M5 (Figure 3). In M5, the largest coefficient was observed for CSF MCP-1 (B = 0.022, SE = 0.005, adjusted p < .001), with additional associations for CSF VCAM-1 (B = 0.015, SE = 0.004, adjusted p = .006), CSF PlGF (B = 0.014, SE = 0.004, adjusted p = .009), plasma VEGF-D (B = 0.013, SE = 0.004, adjusted p = .009), CSF ICAM-1 (B = 0.012, SE = 0.004, adjusted p = .022), and CSF TIMP-3 (B = 0.012, SE = 0.004, adjusted p = .021). No individual vascular protein remained significant after FDR correction in the smaller tau-adjusted M6 subset. Similar results were observed when M5 was restricted to the same participants (N=247) without adjustment for tau (all adjusted p > .05), with nearly identical effect estimates between restricted M5 and M6.

**Figure 3.**
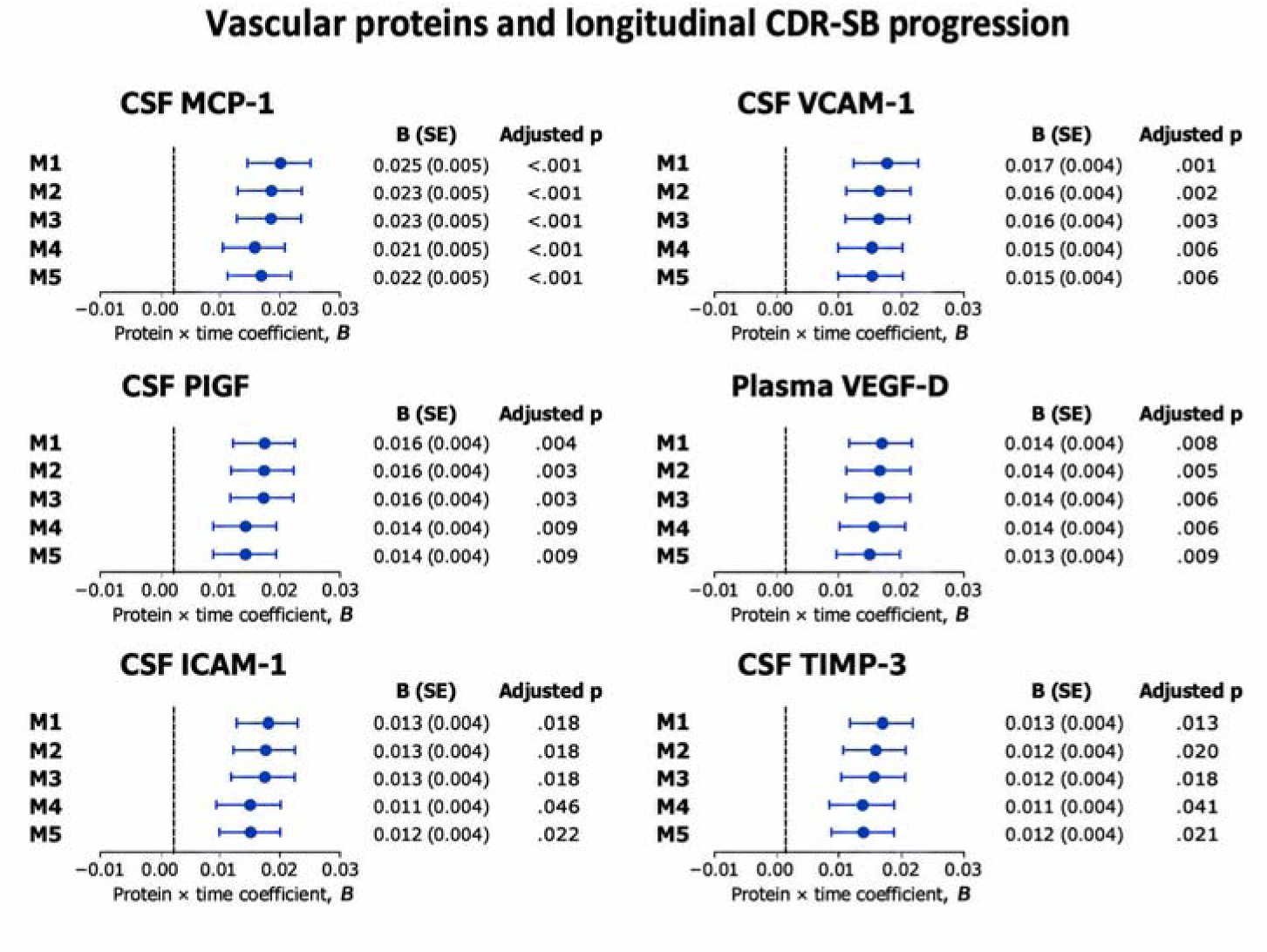
Associations between vascular proteins and longitudinal CDR-SB progression across sequentially adjusted models. Points represent regression coefficients (B) for the interaction between baseline protein levels (per 1-SD higher concentration) and time, with error bars indicating 95% confidence intervals (CIs). CDR-SB scores were transformed as ln(1 + CDR-SB). Models were cumulatively adjusted as follows: M1, protein, time, and protein × time interaction; M2, additionally adjusted for age, sex, education, and APOE ε4 status; M3, additionally adjusted for Framingham Risk Score; M4, additionally adjusted for amyloid PET Centiloids; and M5, additionally adjusted for baseline CDR-SB. Sample sizes were 890 participants (4,148 observations) for M1, 873 (4,071) for M2, 871 (4,066) for M3, 870 (4,062) for M4 and M5. B (SE) indicates the protein × time regression coefficient and standard error. Adjusted p values were calculated using the Benjamini–Hochberg procedure across the 32 individual proteins within each model.

For baseline CDR-SB, baseline WMH burden modified the association with plasma SAA1 (B = 0.070, SE = 0.017, p < .001, adjusted p < .001). For longitudinal CDR-SB progression, cardiovascular risk modified the association with plasma IGFBP-7 (B = −0.027, SE = 0.007, p < .001, adjusted p = .002). No other interactions survived FDR correction. Nominally significant interactions for baseline and longitudinal CDR-SB are reported in Table S12.

### 3.7 Paired CSF–plasma analysis of longitudinal CDR-SB

Among the six individual vascular proteins associated with longitudinal CDR-SB progression (Figure 3), matched plasma and CSF levels were generally weakly correlated (Table S4), with essentially no correlation for TIMP-3 (ρ = −0.012, adjusted p = .694). Paired CSF–plasma analyses identified compartment-specific associations for MCP-1 and VEGF-D (Table 3). In the joint residual model, CSF-enriched MCP-1 was associated with faster CDR-SB progression (B = 0.015, SE = 0.005, adjusted p = .017), while its plasma-enriched signal was not (B = 0.004, SE = 0.004, adjusted p = .490). Plasma-enriched VEGF-D was associated with faster progression (B = 0.012, SE = 0.004, adjusted p = .021), while its CSF-enriched signal was not (adjusted p = .989). These findings remained significant in compartment-specific sensitivity analyses for CSF-enriched MCP-1 (B = 0.015, SE = 0.005, adjusted p = .009) and plasma-enriched VEGF-D (B = 0.012, SE = 0.004, adjusted p = .020).

**Table 3.** Compartment-enriched associations of individual vascular proteins with longitudinal CDR-SB progression.

| **Vascular protein** | **Model** | **Compartment** | **B (SE)** | **Adjusted p** |
|---|---|---|---|---|
| MCP-1 | Joint residual | CSF-enriched | 0.015 (0.005) | .017 |
|  | Joint residual | Plasma-enriched | 0.004 (0.004) | .490 |
|  | CSF-only sensitivity | CSF-enriched | 0.015 (0.005) | .009 |
|  | Plasma-only sensitivity | Plasma-enriched | 0.003 (0.004) | .550 |
| VEGF-D | Joint residual | CSF-enriched | 0.000 (0.004) | .989 |
|  | Joint residual | Plasma-enriched | 0.012 (0.004) | .021 |
|  | CSF-only sensitivity | CSF-enriched | −0.001 (0.004) | .809 |
|  | Plasma-only sensitivity | Plasma-enriched | 0.012 (0.004) | .020 |
| PlGF | Joint residual | CSF-enriched | 0.005 (0.005) | .373 |
|  | Joint residual | Plasma-enriched | 0.000 (0.004) | .989 |
|  | CSF-only sensitivity | CSF-enriched | 0.005 (0.005) | .298 |
|  | Plasma-only sensitivity | Plasma-enriched | 0.000 (0.004) | .984 |
| VCAM-1 | Joint residual | CSF-enriched | 0.008 (0.004) | .195 |
|  | Joint residual | Plasma-enriched | 0.006 (0.004) | .352 |
|  | CSF-only sensitivity | CSF-enriched | 0.008 (0.004) | .125 |
|  | Plasma-only sensitivity | Plasma-enriched | 0.006 (0.004) | .387 |
| TIMP-3 | Joint residual | CSF-enriched | 0.008 (0.004) | .162 |
|  | Joint residual | Plasma-enriched | 0.006 (0.004) | .306 |
|  | CSF-only sensitivity | CSF-enriched | 0.008 (0.004) | .117 |
|  | Plasma-only sensitivity | Plasma-enriched | 0.006 (0.004) | .387 |
| ICAM-1 | Joint residual | CSF-enriched | 0.007 (0.004) | .306 |
|  | Joint residual | Plasma-enriched | −0.003 (0.004) | .677 |
|  | CSF-only sensitivity | CSF-enriched | 0.007 (0.004) | .161 |
|  | Plasma-only sensitivity | Plasma-enriched | −0.003 (0.004) | .550 |

**Note**: B represents the compartment-enriched protein signal × time interaction, expressed as annual change in ln(1 + CDR-SB). In joint residual models, CSF- and plasma-enriched signals were included simultaneously. Compartment-enriched signals were derived from paired plasma and CSF protein concentrations, adjusting for age and sex. Longitudinal models were adjusted for age, sex, education, APOE ε4 status, cardiovascular risk, continuous amyloid burden, and baseline CDR-SB (M5).

### 3.8 Associations of vascular proteins with longitudinal CDR-SB after WMH adjustment

After adding baseline WMH and WMH × time to M5 CDR-SB models, CSF PlGF (B = 0.009, SE = 0.004, adjusted p = .223), plasma VEGF-D (adjusted p = .051), and CSF ICAM-1 (adjusted p = .060) were no longer statistically significant. CSF MCP-1 (B = 0.018, SE = 0.005, adjusted p = .002), CSF VCAM-1 (B = 0.012, SE = 0.004, adjusted p = .044), and CSF TIMP-3 (B = 0.011, SE = 0.004, adjusted p = .044) remained significantly associated with faster clinical progression. Exploratory product-of-coefficients analysis yielded a positive indirect association for CSF PlGF through baseline WMH (a × b = 0.0030; bootstrap 95% CI, 0.0015–0.0046). Because baseline CSF PlGF and WMH were assessed close in time, this should not be interpreted as evidence that WMH causally mediates the association. We found no statistically significant indirect associations for plasma VEGF-D (a × b = 0.0007; 95% CI, −0.0004 to 0.0019) and CSF ICAM-1 (a × b = −0.0005; 95% CI, −0.0022 to 0.0010). CSF-enriched MCP-1 remained associated with faster progression after WMH adjustment (B = 0.014, SE = 0.005, adjusted p = .038), while plasma-enriched VEGF-D did not survive FDR correction (B = 0.010, SE = 0.004, adjusted p = .067).

## 4. Discussion

In this study, we examined associations of vascular proteins measured in paired plasma and CSF samples with WMH burden, WMH progression, and longitudinal cognitive and functional worsening assessed with the CDR-SB. Higher CSF PlGF was associated with greater baseline WMH burden in the primary models, including its CSF-enriched signal. No vascular protein was significantly associated with WMH progression after correction for multiple comparisons in models M1–M5. Six vascular protein measures— CSF MCP-1, CSF VCAM-1, CSF PlGF, plasma VEGF-D, CSF ICAM-1, and CSF TIMP-3— were associated with faster longitudinal CDR-SB progression after adjustment for demographic characteristics, cardiovascular risk, amyloid burden, and baseline CDR-SB. Among these, CSF MCP-1 and plasma VEGF-D showed significant associations for the CSF-enriched and plasma-enriched signals, respectively.

Although greater baseline WMH burden was associated with faster clinical progression, associations with CSF MCP-1, including its CSF-enriched signal, CSF VCAM-1, and CSF TIMP-3 remained significant after adjustment for baseline WMH and its interaction with time. Together, these results suggest that some vascular-related protein measurements may provide information about clinical trajectories that is not fully captured by baseline WMH burden. The PlGF findings fit a developing literature on angiogenic signaling and vascular white matter injury. Gertje et al. associated CSF PlGF with white matter lesion burden, and the MarkVCID Consortium identified PlGF as a potential vascular cognitive impairment marker [9,10].

Additional studies linked circulating PlGF with WMH and cognitive trajectories [11,43], while Kern et al. found that MRI measures of extracellular free water statistically accounted for part of the PlGF-WMH and PlGF-clinical associations [44]. The present study extends this work by examining paired plasma and CSF measurements in relation to both WMH and longitudinal clinical outcomes in ADNI. CSF PlGF remained associated with baseline WMH after accounting for variation related to plasma PlGF, age, and sex. However, the association with baseline WMH did not extend to WMH progression after FDR correction in the primary models; the present finding therefore does not establish PlGF as a marker of subsequent WMH accumulation. Our exploratory power analysis estimated only 23% power to detect the observed CSF PlGF association (B = 0.010) after FDR correction, with an effect of B = 0.019 required for 90% power. Thus, smaller associations may have remained undetected, potentially compounded by measurement variability in longitudinal WMH volume. VandeBunte et al. also reported associations with cognition but not WMH progression [11]; in contrast, a recent BioFINDER preprint reported CSF PlGF associations with both white matter lesion burden and longitudinal change [45]. Differences in cohort composition, MRI follow-up, covariate adjustment, assay method, and sample collection may contribute to these differing findings. Notably, the CSF PlGF-WMH association was not evident in the smaller tau-PET subset even before tau adjustment. This pattern points to differences in sample composition and precision as possible explanations; it does not isolate the contribution of tau to the association.

The associations with longitudinal CDR-SB extend these findings beyond neuroimaging markers to cognitive and functional worsening assessed with the CDR-SB. Higher CSF MCP-1, an inflammatory chemokine involved in monocyte recruitment, had the largest estimated coefficient among the proteins associated with faster CDR-SB worsening in M5, consistent with prior findings linking CSF CCL2/MCP-1 to progression in early AD and mild cognitive impairment [12,13]. Plasma VEGF-D, a vascular growth factor, was also associated with worsening; evidence for VEGF-family proteins in cognition has varied by analyte, cognitive stage, and outcome [15]. CSF VCAM-1 and ICAM-1, endothelial adhesion molecules involved in leukocyte recruitment and vascular inflammation, were also associated with faster clinical worsening, consistent with prior studies linking adhesion molecules to clinical impairment or AD-related cerebrovascular dysfunction [14,46]. Finally, higher CSF TIMP-3, a regulator of extracellular matrix remodeling and protease activity, was associated with faster clinical worsening. Previous research has reported altered CSF TIMP-3 levels in AD dementia, although evidence linking TIMP-3 to longitudinal clinical progression remains limited [47]. These proteins are not specific markers of a single vascular process or cell type. The associations were observed on a log-transformed CDR-SB scale and should not be equated with clinically meaningful change for an individual patient. Moreover, findings from separate single-protein models do not demonstrate that the six markers have additive or superior prognostic performance when used together.

The analyses adjusting for WMH help clarify how these protein associations relate to MRI-visible white matter injury. Greater baseline WMH burden was associated with subsequent CDR-SB worsening, including in the smaller tau-adjusted subset, supporting the clinical relevance of baseline WMH burden. After WMH adjustment, CSF PlGF, plasma VEGF-D, and CSF ICAM-1 did not survive FDR correction. CSF PlGF showed the greatest attenuation (39%), with exploratory path analysis supporting a positive indirect association through baseline WMH. Because CSF PlGF and WMH were measured near the same time and unmeasured causes may influence both, these results should be viewed as compatible with shared vascular injury rather than proof of a causal mediation pathway. The associations for CSF MCP-1, VCAM-1, and TIMP-3 persisted after WMH adjustment, suggesting that these associations are not fully accounted for by the baseline WMH measure used here. This could reflect vascular or inflammatory processes not captured by total WMH, effects of other brain pathologies, or residual confounding; it does not establish that the remaining signals are independent of all cerebrovascular disease.

From a clinical perspective, these findings identify candidate vascular-related biomarkers associated with existing white matter injury, subsequent clinical worsening, or both. While CSF PlGF was associated with baseline WMH burden, the associations of CSF MCP-1, VCAM-1, and TIMP-3 with clinical progression persisted after adjustment for WMH. These findings suggest that certain vascular proteins may reflect processes relevant to clinical deterioration that are not fully captured by total baseline WMH volume. Clinical use would require independent replication and evidence that these measures improve prediction beyond established clinical, imaging, and AD biomarkers, with performance evaluated on the original CDR-SB scale.

Several limitations should be considered. First, ADNI is a selected research cohort with relatively high educational attainment and limited representation of some demographic and clinical populations, potentially restricting the generalizability of our findings. Second, tau PET data were available for a smaller subset of participants, reducing statistical power, while declining MRI follow-up over time limited the evaluation of longer-term WMH progression.

Third, vascular proteins were measured at a single time point, and differences in the timing of biomarker, imaging, and clinical assessments may introduce temporal variability. If vascular markers mediate the association between vascular risk factors and MRI or cognitive outcomes, adjusting for the Framingham Risk Score could represent overadjustment. Our models assumed linear associations between vascular protein concentrations and outcomes, and potential nonlinear or threshold effects were not examined. The observational design also prevents causal interpretation of the associations among vascular proteins, WMH, and clinical decline. Finally, total WMH burden does not capture lesion distribution, microstructural white matter injury, or other manifestations of cerebral small vessel disease. Measurement variability in longitudinal WMH volume may have reduced statistical power to detect associations. Although paired-fluid analyses examined compartment-enriched associations, they did not establish whether associations differed significantly between plasma and CSF. Moreover, compartment-enriched signals derived through residualization do not establish the tissue origin of individual proteins.

In conclusion, our findings suggest that vascular protein associations with clinical progression are not fully accounted for by MRI-visible white matter injury. Future work will use a broader range of imaging markers including indices of white matter microstructure and prefusion. The findings identify candidate markers for future study. Further validation is needed to establish whether these biomarkers provide clinically useful prognostic information beyond existing measures.

## Data Availability

The study used only existing, de-identified human data obtained from the Alzheimer s Disease Neuroimaging Initiative (ADNI) database

https://adni.loni.usc.edu/?utm_source=chatgpt.com

## Acknowledgements

The Alzheimer’s Disease Sequencing Project Phenotype Harmonization Consortium (ADSP-PHC) is funded by the NIA (U24 AG074855, U01 AG068057, and R01 AG059716). Additional acknowledgments include the National Institute on Aging Genetics of Alzheimer’s Disease Data Storage Site (NIAGADS, U19AG024904) at the University of Pennsylvania, funded by NIA. Alzheimer’s Disease Neuroimaging Initiative (ADNI): Data collection and sharing for this project was funded by the Alzheimer’s Disease Neuroimaging Initiative (ADNI) (National Institutes of Health Grant U01 AG024904) and DOD ADNI (Department of Defense award number W81XWH-12-2-0012). ADNI is funded by the National Institute on Aging, the National Institute of Biomedical Imaging and Bioengineering, and through generous contributions from the following: AbbVie, Alzheimer’s Association; Alzheimer’s Drug Discovery Foundation; Araclon Biotech; BioClinica, Inc.; Biogen; Bristol-Myers Squibb Company; CereSpir, Inc.; Cogstate; Eisai Inc.; Elan Pharmaceuticals, Inc.; Eli Lilly and Company; EuroImmun; F. Hoffmann-La Roche Ltd and its affiliated company Genentech, Inc.; Fujirebio; GE Healthcare; IXICO Ltd.; Janssen Alzheimer Immunotherapy Research and Development, LLC.; Johnson and Johnson Pharmaceutical Research and Development, LLC.; Lumosity; Lundbeck; Merck & Co., Inc.; Meso Scale Diagnostics, LLC.; NeuroRx Research; Neurotrack Technologies; Novartis Pharmaceuticals Corporation; Pfizer Inc.; Piramal Imaging; Servier; Takeda Pharmaceutical Company; and Transition Therapeutics. The Canadian Institutes of Health Research is providing funds to support ADNI clinical sites in Canada. Private sector contributions are facilitated by the Foundation for the National Institutes of Health (www.fnih.org). The grantee organization is the Northern California Institute for Research and Education, and the study is coordinated by the Alzheimer’s Therapeutic Research Institute at the University of Southern California. ADNI data are disseminated by the Laboratory for Neuro Imaging at the University of Southern California.

## Consent statement

All human subjects provided written informed consent and permission to share their de-identified data.

