## Supplementary Material for "Plasma and CSF Vascular Proteins Associated with White Matter Hyperintensities and Clinical Decline Across the Cognitive Spectrum"

### **Supplementary materials**

### **Methods**

#### **Vascular proteins**

**Table S1. Selected vascular proteins, biological functions, and supporting references**

| **Biological group** | **Protein** | **Biological functions** | **References** |
| --- | --- | --- | --- |
| **Angiogenesis and VEGF signaling** | PlGF (PGF) | Angiogenesis and vascular remodeling | [9,10] |
|  | VEGF-A (VEGFA) | Angiogenesis and vascular permeability | [9] |
|  | VEGF-D (VEGFD) | Angiogenesis and vascular remodeling | [9] |
|  | VEGFR1 (FLT1) | Regulation of VEGF signaling and angiogenesis | [9] |
|  | VEGFR2 (KDR) | VEGF signaling and endothelial function | [22] |
|  | TIE2 (TEK) | Vascular stability and endothelial signaling | [21] |
| **Endothelial and blood–brain barrier remodeling** | PDGFRβ (PDGFRB) | Pericyte function and blood–brain barrier integrity | [23] |
|  | ICAM-1 (ICAM1) | Endothelial activation and leukocyte adhesion | [24] |
|  | VCAM-1 (VCAM1) | Endothelial activation and leukocyte adhesion | [25] |
|  | TIMP-3 (TIMP3) | Extracellular matrix regulation and vascular remodeling | [26] |
|  | Neprilysin (MME) | Vascular amyloid-β clearance | [27] |
| **Inflammation and vascular injury** | SAA1 | Inflammatory signaling and vascular injury | [28] |
|  | MCP-1 (CCL2) | Monocyte recruitment and vascular inflammation | [9] |
| **Cellular stress and senescence** | GDF-15 (GDF15) | Cellular stress and vascular injury | [29] |
|  | IGFBP-7 (IGFBP7) | Endothelial stress and blood–brain barrier regulation | [30] |
| **Fibroblast growth factor signaling** | FGF-2 (FGF2) | Angiogenesis and vascular repair | [31] |

**Abbreviations:** CCL2, C-C motif chemokine ligand 2; FGF-2, fibroblast growth factor 2; GDF-15, growth differentiation factor 15; ICAM-1, intercellular adhesion molecule 1; IGFBP-7, insulin-like growth factor-binding protein 7; MCP-1, monocyte chemoattractant protein 1; MME, membrane metalloendopeptidase; PDGFRβ, platelet-derived growth factor receptor β; PlGF, placental growth factor; SAA1, serum amyloid A1; TIE2, tyrosine kinase with immunoglobulin-like and EGF-like domains 2; TIMP-3, tissue inhibitor of metalloproteinases 3; VCAM-1, vascular cell adhesion molecule 1; VEGF, vascular endothelial growth factor; VEGFR, vascular endothelial growth factor receptor. **Note:** Protein names or commonly used abbreviations are presented first, followed by gene symbols in parentheses. Biological groups are not mutually exclusive. References were selected from the previously assembled literature review and support the biological rationale for including each protein. Evidence for VEGFR2, neprilysin, IGFBP-7, and FGF-2 is primarily mechanistic, pathway-related, or derived from related cerebrovascular outcomes.

#### **Statistical analysis (4-year follow-up window for longitudinal WMH analyses)**

The 4-year follow-up window for longitudinal WMH analyses was evaluated based on follow-up availability, selective retention, and trajectory stability. Time was calculated in elapsed years from baseline WMH assessment. We examined the number of WMH measurements, maximum follow-up duration, and participant availability across annual windows. When multiple observations occurred within a window, the assessment closest to the target year was retained.

Adjacent-window retention was evaluated using logistic regression to determine whether WMH change from baseline predicted observation in the subsequent year, with odds ratios expressed per standard deviation of WMH change. Between-group differences were assessed using Welch's t-tests, Mann–Whitney U tests, and Cohen's d, with false discovery rate correction applied to logistic regression and Welch's test results. Within-participant WMH changes between Years 4 and 5 were examined using paired t-tests and Wilcoxon signed-rank tests.

Trajectory stability was evaluated by comparing LME model estimates across increasing follow-up durations and a piecewise time model to assess changes in WMH progression after Year 4. Differences in extended follow-up availability across ADNI phases were assessed using chi-square tests. These analyses informed the selection of the first 4 years for primary WMH analyses, with all available follow-up examined in sensitivity analyses (Supplementary Table S2).

### **Results**

#### **Cohort characteristics**

The complete longitudinal WMH dataset included 816 participants and 4,404 observations (Table S2). Within the first 4 years, 800 participants (98.0%) had at least two WMH measurements and 689 (84.4%) had at least three. Median maximum follow-up was 4.12 years. The number of participants contributing observations varied across annual windows, with 367 participants observed at Year 4 and 107 at Year 5.

Among participants observed at Year 4, 56 (15.3%) also had a Year-5 assessment. These participants had lower Year-4 WMH change than those without a Year-5 assessment (0.004 vs 0.180; p = .003). Greater Year-4 WMH change was associated with lower odds of observation at Year 5 (OR per 1-SD increase, 0.63; 95% CI, 0.47–0.85; adjusted p= .018). Similar associations were observed for the Year 5–6 and Year 6–7 transitions (both adjusted p= .021). Extended follow-up availability also differed across ADNI phases (χ²(2) = 53.75, p < .001).

Among participants observed at both Years 4 and 5 (n = 56), the within-participant difference in WMH change was not statistically significant (p = .183). The piecewise mixed-effects model also showed no significant change in the WMH progression slope after Year 4 (B = −0.0046, SE = 0.0052, p = .377). Together, these findings indicated reduced and potentially selective follow-up beyond Year 4, supporting the use of a 4-year window for primary longitudinal WMH analyses, with complete available follow-up examined in sensitivity analyses.

**Table S2. Longitudinal WMH data availability, participant retention, and trajectory diagnostics supporting the 4-year follow-up**

| **Analysis** | **Result** |
| --- | --- |
| **Overall longitudinal dataset** |  |
| Participants | 816 |
| WMH observations | 4,404 |
| **Primary 0–4-year window** |  |
| Participants with ≥2 measurements | 800 (98.0%) |
| Participants with ≥3 measurements | 689 (84.4%) |
| Total WMH observations | 3,279 |
| **Maximum follow-up** |  |
| ≥1 year | 800 (98.0%) |
| ≥2 years | 688 (84.3%) |
| ≥3 years | 540 (66.2%) |
| ≥4 years | 491 (60.2%) |
| ≥5 years | 347 (42.5%) |
| ≥6 years | 287 (35.2%) |
| ≥7 years | 187 (22.9%) |
| ≥8 years | 132 (16.2%) |
| ≥9 years | 98 (12.0%) |
| ≥10 years | 75 (9.2%) |
| Median maximum follow-up | 4.12 years |
| **Annual-window availability** |  |
| Year 0 | 816 (100%) |
| Year 1 | 671 (82.2%) |
| Year 2 | 599 (73.4%) |
| Year 3 | 168 (20.6%) |
| Year 4 | 367 (45.0%) |
| Year 5 | 107 (13.1%) |
| Year 6 | 217 (26.6%) |
| Year 7 | 141 (17.3%) |
| Year 8 | 114 (14.0%) |
| Year 9 | 51 (6.3%) |
| **Adjacent-window retention and selection** |  |
| Year 1 → Year 2 | 495/671 (73.8%); OR=0.99 (95% CI, 0.83–1.17), p=.894, q=.895 |
| Year 2 → Year 3 | 116/599 (19.4%); OR=0.81 (95% CI, 0.65–0.99), p=.045, q=.090 |
| Year 3 → Year 4 | 78/168 (46.4%); OR=1.02 (95% CI, 0.75–1.38), p=.895, q=.895 |
| Year 4 → Year 5 | **56/367 (15.3%); OR=0.63 (95% CI, 0.47–0.85), p=.002, q=.018** |
| Year 5 → Year 6 | 50/107 (46.7%); OR=0.54 (95% CI, 0.35–0.83), p=.005, q=.021 |
| Year 6 → Year 7 | 70/217 (32.3%); OR=0.66 (95% CI, 0.49–0.90), p=.008, q=.021 |
| Year 7 → Year 8 | 44/141 (31.2%); OR=0.73 (95% CI, 0.51–1.05), p=.090, q=.144 |
| Year 8 → Year 9 | 27/114 (23.7%); OR=0.83 (95% CI, 0.53–1.30), p=.428, q=.571 |
| **Year 4 → Year 5 selection characteristics** |  |
| Year-4 participants observed at Year 5 | 56 |
| Year-4 participants not observed at Year 5 | 311 |
| Mean Year-4 WMH change, observed at Year 5 | 0.004 |
| Mean Year-4 WMH change, not observed at Year 5 | 0.180 |
| Mean difference | −0.177 |
| Welch test | p=.003 |
| Mann–Whitney test | p=.005 |
| Cohen's d | −0.45 |
| **Paired Year 4 → Year 5 trajectory** |  |
| Participants observed at both Years 4 and 5 | 56 |
| Mean WMH change at Year 4 | 0.004 |
| Mean WMH change at Year 5 | −0.073 |
| Mean within-participant change (Year 5 − Year 4) | −0.077 |
| Paired t-test | p=.183 |
| Wilcoxon signed-rank test | p=.215 |
| **Trajectory stability** |  |
| WMH slope, Years 0–4 | B=0.0375/year (SE=0.0034), p<.001 |
| Change in slope after Year 4 | B=−0.0046 (SE=0.0052), p=.377 |
| WMH slope after Year 4 | B=0.0329/year (SE=0.0046), p<.001 |
| **Phase dependence of extended follow-up** |  |
| ADNI phase × follow-up >4 years | χ²(2)=53.75, p<.001 |

**Note:** Values are presented as n (%), regression estimates, or test statistics, as appropriate. Percentages for follow-up availability are calculated relative to the full cohort (N=816). Annual windows were centered on integer years (±0.5 years), except Year 0, which represented baseline. When multiple WMH assessments occurred within an annual window, the assessment closest to the target year was selected. Annual windows were used for descriptive and retention analyses; longitudinal mixed-effects models used continuous elapsed time. Odds ratios (ORs) represent the odds of observation in the subsequent annual window per standard deviation higher WMH change from baseline. The q-values were calculated using the Benjamini–Hochberg false discovery rate procedure. WMH change was calculated using log-transformed WMH residualized for total brain volume.

**Correlations among vascular proteins, WMH, CDR-SB, and AD pathology**

**Table S3. Strongest pairwise correlations among vascular proteins**

| **Protein 1** | **Protein 2** | **N** | **Spearman ρ** | **Adjusted p** |
| --- | --- | --- | --- | --- |
| CSF VEGF-A | CSF TIMP-3 | 994 | 0.716 | <.001 |
| CSF VEGF-A | CSF TIE2 | 994 | 0.684 | <.001 |
| CSF VEGF-A | CSF VCAM-1 | 994 | 0.670 | <.001 |
| CSF TIE2 | CSF TIMP-3 | 994 | 0.657 | <.001 |
| CSF VEGFR1 | CSF TIMP-3 | 994 | 0.614 | <.001 |
| CSF TIE2 | CSF VCAM-1 | 994 | 0.597 | <.001 |
| Plasma PDGFRβ | CSF PDGFRβ | 994 | 0.579 | <.001 |
| CSF VCAM-1 | CSF TIMP-3 | 994 | 0.578 | <.001 |
| CSF VEGF-A | CSF VEGFR1 | 994 | 0.548 | <.001 |
| CSF VEGF-A | CSF ICAM-1 | 994 | 0.525 | <.001 |

**Note:** The 10 strongest correlations by absolute Spearman ρ are shown among 496 unique pairwise comparisons among the 32 individual plasma and CSF vascular protein measures. FDR correction was applied across all pairwise comparisons.

**Table S4. Significant correlations between matched plasma and CSF vascular proteins**

| **Protein** | **N** | **Spearman ρ** | **Adjusted p** |
| --- | --- | --- | --- |
| PDGFRβ | 994 | 0.579 | <.001 |
| GDF-15 | 994 | 0.494 | <.001 |
| VEGFR2 | 994 | 0.436 | <.001 |
| MCP-1 | 994 | 0.164 | <.001 |
| ICAM-1 | 994 | 0.158 | <.001 |
| PlGF | 994 | 0.154 | <.001 |
| Serum Amyloid A1 | 994 | 0.153 | <.001 |
| VEGF-D | 994 | 0.100 | .003 |
| VCAM-1 | 994 | 0.098 | .003 |
| TIE2 | 994 | 0.096 | .004 |
| IGFBP-7 | 994 | 0.081 | .016 |

**Note:** 11 of the 16 matched plasma–CSF vascular protein pairs showed significant correlations after FDR correction and are presented in the table. FDR correction was applied across all 16 comparisons.

**Table S5. Strongest correlations of vascular proteins with baseline WMH burden**

| **Protein** | **Compartment** | **N** | **Spearman ρ** | **Adjusted p** |
| --- | --- | --- | --- | --- |
| PlGF | CSF | 994 | 0.262 | <.001 |
| IGFBP-7 | Plasma | 994 | 0.210 | <.001 |
| GDF-15 | Plasma | 994 | 0.209 | <.001 |
| MCP-1 | CSF | 994 | 0.176 | <.001 |
| VCAM-1 | Plasma | 994 | 0.158 | <.001 |
| VCAM-1 | CSF | 994 | 0.156 | <.001 |
| PlGF | Plasma | 994 | 0.156 | <.001 |
| VEGF-D | Plasma | 994 | 0.133 | <.001 |
| GDF-15 | CSF | 994 | 0.129 | <.001 |
| ICAM-1 | CSF | 994 | 0.121 | <.001 |

**Note:** The 10 strongest correlations by absolute Spearman ρ are shown among the 32 individual plasma and CSF vascular protein measures. FDR correction was applied across all 32 comparisons.

**Table S6. Significant correlations of vascular proteins with baseline CDR-SB**

| **Protein** | **Compartment** | **N** | **Spearman ρ** | **Adjusted p** |
| --- | --- | --- | --- | --- |
| MCP-1 | CSF | 994 | 0.131 | .001 |
| GDF-15 | CSF | 994 | 0.105 | .010 |
| IGFBP-7 | CSF | 994 | 0.103 | .010 |
| VCAM-1 | CSF | 994 | 0.103 | .010 |
| ICAM-1 | CSF | 994 | 0.100 | .011 |
| PlGF | CSF | 994 | 0.086 | .037 |
| GDF-15 | Plasma | 994 | 0.083 | .042 |

**Note:** The significant correlations by absolute Spearman ρ are shown among 32 individual vascular protein measures. FDR correction was applied across all 32 comparisons.

**Table S7. Significant correlations of vascular proteins with AD pathology**

| **AD pathology** | **Protein** | **Compartment** | **N** | **Spearman ρ** | **Adjusted p** |
| --- | --- | --- | --- | --- | --- |
| Amyloid | TIMP-3 | CSF | 959 | 0.126 | .002 |
| Amyloid | MCP-1 | CSF | 959 | 0.123 | .002 |
| Amyloid | ICAM-1 | CSF | 959 | 0.121 | .002 |
| Amyloid | Neprilysin/CD10 | Plasma | 959 | −0.108 | .006 |
| Amyloid | VCAM-1 | CSF | 959 | 0.106 | .007 |
| Amyloid | VEGFR1 | CSF | 959 | 0.099 | .012 |
| Amyloid | PlGF | CSF | 959 | 0.096 | .013 |
| Amyloid | VCAM-1 | Plasma | 959 | 0.089 | .024 |
| Amyloid | PDGFRβ | Plasma | 959 | 0.079 | .049 |

**Note:** Associations were assessed using Spearman correlations with continuous amyloid burden (Centiloid) and meta-temporal tau PET SUVR. Nine individual vascular proteins were significantly correlated with amyloid burden after FDR correction. No individual vascular protein was significantly correlated with meta-temporal tau burden after FDR correction (N = 329).

#### **Associations of vascular proteins with baseline and longitudinal WMH**

**Table S8. Associations of vascular proteins with WMH progression over four years (nominal p < .05)**

| **Model** | **Protein** | **Compartment** | **B (SE)** | **p** | **Adjusted p** |
| --- | --- | --- | --- | --- | --- |
| M1 | Neprilysin | Plasma | −0.009 (0.004) | .033 | .555 |
| M1 | PlGF | CSF | 0.009 (0.004) | .035 | .555 |
| M2 | PlGF | CSF | 0.010 (0.004) | .021 | .428 |
| M2 | Neprilysin | Plasma | −0.009 (0.004) | .027 | .428 |
| M2 | TIE2 | Plasma | −0.008 (0.004) | .048 | .510 |
| M3 | PlGF | CSF | 0.010 (0.004) | .021 | .439 |
| M3 | Neprilysin | Plasma | −0.009 (0.004) | .027 | .439 |
| M3 | TIE2 | Plasma | −0.008 (0.004) | .049 | .521 |
| M4 | PlGF | CSF | 0.010 (0.004) | .023 | .510 |
| M4 | Neprilysin | Plasma | −0.009 (0.004) | .032 | .510 |
| M4 | TIE2 | Plasma | −0.008 (0.004) | .050 | .529 |
| M5 | PlGF | CSF | 0.010 (0.004) | .023 | .516 |
| M5 | Neprilysin | Plasma | −0.009 (0.004) | .032 | .516 |
| M5 | TIE2 | Plasma | −0.008 (0.004) | .050 | .530 |
| M6 | VEGFR2 | CSF | −0.028 (0.009) | .001 | .032 |
| M6 | VEGFR1 | Plasma | −0.020 (0.009) | .028 | .454 |

**Note:** B represents the protein × time interaction, estimating annual change in log-transformed WMH residualized for total brain volume per 1-SD higher baseline protein level. Only individual vascular proteins with nominal p < .05 in at least one model are shown. Benjamini–Hochberg FDR correction was applied across the 32 individual plasma and CSF protein measures separately within each model.

**Table S9. Associations of vascular proteins with WMH progression using all available follow-up (nominal p < .05)**

| **Model** | **Protein** | **Compartment** | **B (SE)** | **p** | **Adjusted p** |
| --- | --- | --- | --- | --- | --- |
| M1 | VEGFR1 | Plasma | −0.0057 (0.0029) | .048 | .985 |
| M5 | ICAM-1 | Plasma | −0.0063 (0.0030) | .038 | .660 |
| M5 | VEGFR1 | Plasma | −0.0061 (0.0030) | .041 | .660 |
| M6 | VEGFR2 | CSF | −0.0151 (0.0047) | .001 | .042 |

**Note:** B represents the protein × time interaction, estimating annual change in log-transformed WMH residualized for total brain volume per 1-SD higher baseline protein level. Only individual vascular proteins with nominal p < .05 in at least one model are shown. Benjamini–Hochberg FDR correction was applied across the 32 individual plasma and CSF protein measures separately within each model.

**Table S10. Nominal interactions of vascular proteins with amyloid status, FRS, and clinical diagnosis for baseline WMH burden and 4-year WMH progression**

| **Outcome** | **Moderator** | **Vascular protein** | **B (SE)** | **p** | **Adjusted p** |
| --- | --- | --- | --- | --- | --- |
| Baseline WMH | Amyloid status | CSF MCP-1 | 0.155 (0.051) | .002 | .077 |
| Baseline WMH | Amyloid status | CSF PlGF | 0.114 (0.051) | .021 | .402 |
| Longitudinal WMH | Amyloid status | Plasma IGFBP-7 | 0.019 (0.008) | .020 | .378 |
| Longitudinal WMH | Amyloid status | CSF FGF-2 | 0.019 (0.008) | .024 | .378 |
| Longitudinal WMH | FRS | Plasma IGFBP-7 | −0.016 (0.006) | .011 | .182 |
| Longitudinal WMH | FRS | Plasma TIMP-3 | −0.011 (0.004) | .011 | .182 |
| Longitudinal WMH | FRS | Plasma FGF-2 | −0.008 (0.004) | .035 | .376 |

**Note:** B represents the protein × moderator interaction coefficient at baseline and protein × moderator × time in longitudinal models. Only nominally significant interactions (p < .05) are shown. No interaction survived FDR correction. No diagnosis interactions met the table's reporting threshold.

#### **Associations of baseline WMH with baseline and longitudinal CDR-SB**

**Table S11. Association of baseline WMH burden with baseline and longitudinal CDR-SB**

| **Model** | **Baseline CDR-SB** **B (SE)** | **p-value** | **CDR-SB Progression** **B (SE)** | **p-value** |
| --- | --- | --- | --- | --- |
| M1 | 0.127 (0.019) | <.001 | 0.027 (0.004) | <.001 |
| M2 | 0.118 (0.020) | <.001 | 0.026 (0.004) | <.001 |
| M3 | 0.105 (0.020) | <.001 | 0.025 (0.004) | <.001 |
| M4 | 0.085 (0.019) | <.001 | 0.023 (0.004) | <.001 |
| M5 | — | — | 0.023 (0.004) | <.001 |
| M6 | 0.070 (0.035) | .045 | 0.016 (0.007) | .014 |

**Note:** CDR-SB was modeled as ln(1 + CDR-SB). Baseline B represents the association per 1-SD higher baseline WMH burden. Longitudinal B represents the baseline WMH × time interaction, estimating the association with annual CDR-SB change. Models M1–M4 sequentially adjusted for demographic characteristics, APOE genotype, cardiovascular risk, and amyloid PET Centiloids. Longitudinal M5 additionally adjusted for baseline CDR-SB, and M6 further adjusted for meta-temporal tau PET SUVR. All adjustment covariates entered as main effects only. Baseline M5 was omitted, and baseline M6 included tau PET without adjustment for baseline CDR-SB.

#### **Associations of vascular proteins with baseline and longitudinal CDR-SB**

**Table S12. Interactions of vascular proteins with baseline WMH, amyloid status, FRS, and clinical diagnosis for baseline CDR-SB and longitudinal CDR-SB progression**

| **Outcome** | **Moderator** | **Vascular Protein** | **B (SE)** | **p-value** | **Adjusted p-value** |
| --- | --- | --- | --- | --- | --- |
| Baseline CDR-SB | Amyloid status | CSF IGFBP-7 | 0.099 (0.040) | .013 | .407 |
| Baseline CDR-SB | Amyloid status | CSF TIE2 | −0.081 (0.038) | .032 | .520 |
| Baseline CDR-SB | Baseline WMH | Plasma Serum Amyloid A1 | 0.070 (0.017) | <.001 | <.001 |
| Baseline CDR-SB | Baseline WMH | CSF VEGFR2 | −0.031 (0.014) | .025 | .397 |
| Baseline CDR-SB | Clinical diagnosis | CSF GDF-15 | — | .050 ᵃ | .858 |
| Longitudinal CDR-SB | Amyloid status | CSF TIMP-3 | 0.020 (0.007) | .006 | .185 |
| Longitudinal CDR-SB | Amyloid status | Plasma Neprilysin/CD10 | −0.016 (0.007) | .030 | .347 |
| Longitudinal CDR-SB | Amyloid status | Plasma VCAM-1 | 0.016 (0.008) | .033 | .347 |
| Longitudinal CDR-SB | Baseline WMH | CSF TIMP-3 | 0.011 (0.004) | .007 | .223 |
| Longitudinal CDR-SB | Baseline WMH | CSF Serum Amyloid A1 | 0.017 (0.007) | .016 | .257 |
| Longitudinal CDR-SB | Baseline WMH | Plasma FGF-2 | 0.010 (0.004) | .028 | .302 |
| Longitudinal CDR-SB | FRS | Plasma IGFBP-7 | −0.027 (0.007) | <.001 | .002 |
| Longitudinal CDR-SB | FRS | Plasma VCAM-1 | −0.014 (0.006) | .010 | .137 |
| Longitudinal CDR-SB | FRS | CSF VEGFR2 | −0.009 (0.004) | .013 | .137 |
| Longitudinal CDR-SB | FRS | Plasma PlGF | −0.011 (0.005) | .030 | .238 |
| Longitudinal CDR-SB | FRS | Plasma VEGFR1 | −0.011 (0.005) | .037 | .238 |

ᵃ For clinical diagnosis, p-value represents the global Wald test of the protein × diagnosis interaction; therefore, a single B and SE are not reported. For CSF GDF-15, the diagnosis-specific interaction coefficients were B = 0.048 (SE = 0.020) for diagnosis 2 versus 1 and B = 0.005 (SE = 0.033) for diagnosis 3 versus 1.

**Note:** CDR-SB was modeled as log(CDR-SB + 1). For baseline CDR-SB, B represents the protein × moderator interaction on the transformed outcome scale. For longitudinal CDR-SB, B represents the protein × moderator × time interaction, estimating differences in annual change in log(CDR-SB + 1). Individual interaction coefficients are reported for continuous and binary moderators, while interactions involving clinical diagnosis were evaluated using a global Wald test.
